# Estimating the effects of updated Basic Income schemes on mental and physical health among adults in the UK via 15 waves of Understanding Society: A microsimulation study

**DOI:** 10.64898/2026.12.15.26370594

**Authors:** Howard Reed, Anna Thew, Aase Villadsen, Hareth Al-Janabi, Sarah Stewart-Brown, Andrew Suggitt, Julia Hines, Jason Madan, Peter McMeekin, Matthew Smith, Kate Pickett, Matthew Johnson, Elliott Johnson

## Abstract

Basic Income, a largely unconditional, regular payment to all permanent residents, has been proposed as an upstream public health intervention. We previously estimated that it could prevent or postpone many cases of clinically significant depressive disorder and physical health problems among UK adults. Here, we test the robustness of our income-health model to refinements recommended through structured expert scrutiny and apply it to newly costed schemes for 2026/27, including a starter scheme that is effectively fiscally neutral in static terms. We estimated a within-between model using an unbalanced panel of 15 waves of Understanding Society (around 519,000 observations) and applied the between-person coefficients to household income changes microsimulated on the same sample for three schemes: Scheme 1 (starter; per week): £96 per working-age adult, £242 per pensioner, £56 per child; Scheme 2 (halfway): £210, £242, £111; Scheme 3 (Minimum Income Standard): £323, £275, £166. Higher income was strongly and robustly associated with better mental and physical health. Scheme 1 was estimated to prevent or postpone 110,000 cases of depressive disorder and 105,000 cases of physical health problems each year and to gain 29,000 quality-adjusted life years (QALYs) (95 per cent confidence interval: 26,000 to 32,000), valued at £1.01 billion at £35,000 per QALY or £2.02 billion at the HM Treasury Green Book valuation of £70,000, and 38,000 years of life, with health and social care savings of £122 million. Scheme 3 was estimated to prevent or postpone 777,000 cases of depressive disorder and 742,000 cases of physical health problems and to gain 204,000 QALYs (95 per cent confidence interval: 184,000 to 224,000), valued at £7.13 billion or £14.25 billion, and 263,000 years of life, with health and social care savings of £861 million. An effectively fiscally neutral starter scheme could therefore yield substantial population health gains.

## Introduction

Associations between income and health have been established across a wide range of outcomes, including self-rated health and mortality [1,2], children’s outcomes [3] and adult mental health and wellbeing [4]. Supporting Pickett and Wilkinson’s [5] causal review, Adeline and Delattre [6] found support both for the absolute income hypothesis, that income has a positive and concave effect on health, and for the income inequality hypothesis, that inequality affects the health of nearly all members of a society. A recent review has questioned the latter [7], although controlling for individual income in multilevel models may over-control for factors on the causal pathway. The balance of evidence supports the view that increasing the quantity, security and predictability of income may be the ‘ultimate “multipurpose” policy instrument’ [8].

Basic Income is a largely unconditional, secure and regular payment to all permanent residents, regardless of employment status or income. It has been proposed as an upstream intervention to improve population health by increasing the size, security and predictability of income [9]. We anticipate that its effects would operate via the pathways shown in Fig 1. Fig 1 sets out anticipated pathways to health and the potential fiscal returns from improved health; it is not a full account of the economic effects of Basic Income. In this study, Scheme 1 is made effectively fiscally neutral by design, through tax and benefit reform, rather than through reduced public spending or higher tax yields resulting from improved health; any such returns would be additional, and would help to narrow the funding gaps of Schemes 2 and 3. The figure also omits potential adverse effects, such as reduced labour supply or tax avoidance among high earners facing higher marginal tax rates [10], which our static microsimulation does not capture (see Discussion). However, evidence on the effects of increased progressive taxation of high earners shows examples of emigration restricted to the wealthiest 0.1 per cent, no negative effect on investment and dividends or bankruptcies, but significant increases in tax yields to fund reform even after controlling for out-migration [11].

**Fig 1.**
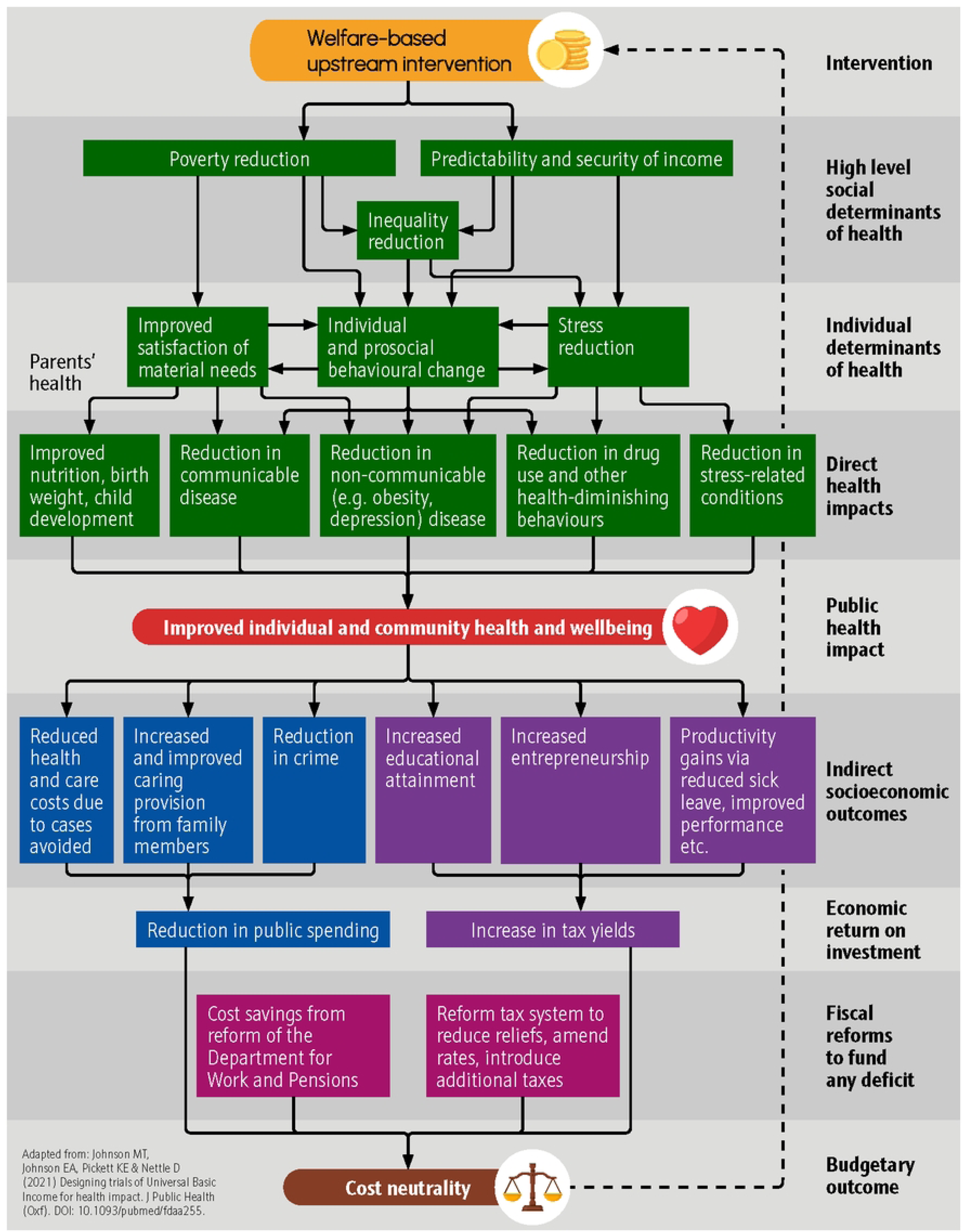
Basic Income model of health impact. Adapted from Johnson et al [9].

In previous work, we combined a within-between model of the relationship between income and health, estimated using 12 waves of Understanding Society, with economic microsimulation of three Basic Income schemes. We estimated that, depending on the scheme, between 124,000 and 1.005 million cases of depressive disorder and between 118,000 and 1.042 million cases of physical health problems could be prevented or postponed among adults in the United Kingdom (UK) each year, gaining between 129,000 and 655,000 quality-adjusted life years (QALYs) [12]. Other microsimulation studies have focused on mental health among young people [13] or among adults aged 25 to 64, using a dynamic model in which labour supply assumptions strongly influence estimated effects [14].

Since that analysis, three developments have made an update necessary. First, three further waves of Understanding Society have been released. Second, an interdisciplinary Expert Panel, convened within a National Institute for Health and Care Research (NIHR) project that uses structured expert elicitation to examine the credibility of evidence for welfare as a public health measure, reviewed our model and recommended a series of methodological refinements. Panel members questioned, among other things, the use of a balanced panel, the choice of health measures and binary thresholds, the use of household rather than individual income, the assumption that income has the same relationship with health across regions and the omission of income volatility [15,16]. Third, we have redesigned and recosted our Basic Income schemes for the 2026/27 tax year, using new Minimum Income Standard (MIS) budgets and a progressive income tax schedule that makes the starter scheme effectively fiscally neutral in static terms [17].

In this article, we combine these developments. This is the first microsimulation of the health effects of Basic Income whose underlying model has been revised in response to structured expert elicitation. Estimating the income-health model and the microsimulation on the same nationally representative panel also allows QALYs to be estimated directly and consistently. We seek to answer the following questions:

1. How robust is the relationship between household income and mental and physical health to the refinements recommended by the Expert Panel?
2. To what extent would cases of mental and physical health problems be affected by the updated Basic Income schemes?
3. What is the likely social return on investment from these health effects, in terms of QALYs and their monetary value?
4. What are the likely savings for the National Health Service (NHS), personal social services and patients?
5. How are the health gains distributed across the income distribution?

## Methods

### Study design and data

We modelled the relationship between health and net equivalised household income, controlling for individual and household characteristics, using Waves 1 to 15 of Understanding Society: the UK Household Longitudinal Study (UKHLS), with data collected between 2009 and 2024. UKHLS collects socioeconomic, demographic and health data from approximately 40,000 households per wave. Where some health variables were not collected in every wave, we used the waves in which they were available. In our previous work, we used a balanced panel of individuals observed in all 12 waves, of just under 7,000 individuals per wave [12,18]. Following discussion with the Expert Panel, we instead used an unbalanced panel of all adults with at least two consecutive waves of data. This gives around 519,000 observations across 15 waves, compared with around 120,000 for a balanced panel, which allows the relationship between income and health to be estimated with greater precision. Data were accessed between 02/03/2026-25/11/2026. No identifying information was included in the dataset. The characteristics of the sample are shown in Table 1.

**Table 1.** UKHLS unbalanced panel sample characteristics, Waves 1-15.

| Characteristic | n | % |
|---|---|---|
| *Sample size* |  |  |
| Observations (person-waves) | 519,479 |  |
| Individuals | 90,507 |  |
| *Age (years)* | *Mean* | *Standard deviation* |
| Mean age | 48.72 | 18.47 |
| *Age group* | *n* | *%* |
| 16-24 | 63,038 | 12.13% |
| 25-34 | 70,379 | 13.55% |
| 35-44 | 86,691 | 16.69% |
| 45-54 | 94,605 | 18.21% |
| 55-64 | 86,151 | 16.58% |
| 65-74 | 72,114 | 13.88% |
| 75 and over | 46,501 | 8.95% |
| *Sex* |  |  |
| Male | 230,552 | 44.38% |
| Female | 288,927 | 55.62% |
| *Ethnicity* |  |  |
| White British | 415,858 | 80.05% |
| White Other | 24,213 | 4.66% |
| Mixed or multiple ethnic groups | 9,048 | 1.74% |
| Indian/Pakistani/Bangladeshi | 39,201 | 7.55% |
| Other Asian or Asian British | 6,900 | 1.33% |
| Black, African, Caribbean or Black British | 18,572 | 3.58% |
| Other ethnic group | 3,560 | 0.69% |
| Missing | 2,127 | 0.41% |
| *Born in the UK* |  |  |
| Yes | 443,230 | 85.32% |
| No | 67,480 | 12.99% |
| Missing | 8,769 | 1.69% |
| *Region* |  |  |
| North East | 19,366 | 3.73% |
| North West | 53,118 | 10.23% |
| Yorkshire and the Humber | 43,094 | 8.30% |
| East Midlands | 38,137 | 7.34% |
| West Midlands | 43,038 | 8.28% |
| East of England | 44,988 | 8.66% |
| London | 58,910 | 11.34% |
| South East | 63,189 | 12.16% |
| South West | 43,049 | 8.29% |
| Wales | 34,612 | 6.66% |
| Scotland | 45,911 | 8.84% |
| Northern Ireland | 31,876 | 6.14% |
| Missing | 191 | 0.04% |
| *Urban or rural* |  |  |
| Urban | 390,529 | 75.18% |
| Rural | 128,950 | 24.82% |
| *Highest qualification* |  |  |
| Degree | 138,000 | 26.56% |
| Other higher education below degree level | 62,658 | 12.06% |
| A-level or equivalent | 108,624 | 20.91% |
| General Certificate of Secondary Education (GCSE) or equivalent | 104,678 | 20.15% |
| Other qualification | 44,676 | 8.60% |
| No qualification | 54,719 | 10.53% |
| Missing | 6,124 | 1.18% |
| *Marital status* |  |  |
| Single (never married) | 114,624 | 22.07% |
| Married or in a civil partnership | 275,010 | 52.94% |
| Living as a couple | 56,637 | 10.90% |
| Separated or divorced | 42,296 | 8.14% |
| Widowed | 29,699 | 5.72% |
| Missing (including proxy interviews) | 1,213 | 0.23% |
| *Employment status* |  |  |
| Employed | 250,113 | 48.15% |
| Self-employed | 38,579 | 7.43% |
| Unemployed | 23,478 | 4.52% |
| Retired | 126,828 | 24.41% |
| Long-term sick or disabled | 17,023 | 3.28% |
| Looking after family or home | 26,990 | 5.20% |
| Student | 31,288 | 6.02% |
| Other | 4,936 | 0.95% |
| Missing | 244 | 0.05% |
| *Housing tenure* |  |  |
| Owned outright | 179,290 | 34.51% |
| Owned with a mortgage | 198,356 | 38.18% |
| Social rent | 77,992 | 15.02% |
| Private rent | 59,793 | 11.51% |
| Other | 1,376 | 0.26% |
| Missing | 2,672 | 0.51% |
| *Health measures* | *Mean* | *Standard deviation* |
| Mean Mental Component Summary (MCS-12) score | 48.75 | 10.40 |
| Mean Physical Component Summary (PCS-12) score | 49.39 | 11.16 |
| Mean Short-Form Six-Dimension version 2 (SF-6Dv2) score | 0.7640 | 0.1402 |
| *Proportion below threshold* | *n* | *%* |
| MCS-12 ≤ 45.6 (original threshold) | 164,365 | 31.64% |
| MCS-12 ≤ 43.2 (revised threshold) | 134,469 | 25.89% |
| PCS-12 ≤ 50.0 (original threshold) | 197,737 | 38.06% |
| PCS-12 ≤ 45.4 (revised threshold) | 142,375 | 27.41% |
| *Net equivalised household income quintile* |  |  |
| 1 (poorest) | 89,215 | 17.18% |
| 2 | 96,473 | 18.57% |
| 3 | 105,322 | 20.28% |
| 4 | 114,189 | 21.98% |
| 5 (richest) | 114,280 | 22.00% |

Note: unbalanced panel of adults observed in at least two consecutive waves; counts are person-waves, and individuals contribute different numbers of waves. Percentages are of all 519,479 observations, with missing values shown separately.

We used the Landman Economics Tax-Transfer Model (TTM), with UKHLS incomes uprated to 2026/27 prices and incomes, to microsimulate net equivalised household incomes under the current 2026/27 tax-benefit system and under each Basic Income scheme [19]. The fiscal effects of the schemes were estimated separately, using the TTM running on the 2023/24 Family Resources Survey (FRS).

### Basic Income schemes

We modelled three schemes, broadly designed to provide pathways towards pre-tax MIS levels, the income that members of the public agree households need for a minimum acceptable standard of living [20]. The schemes and their accompanying tax and benefit changes are described in full in Reed et al [19], and summarised in Table 2. Scheme 1 pays working-age adults close to the Universal Credit standard allowance for a single adult and pays pensioners just above the full new State Pension. Scheme 3 pays working-age adults the MIS budget for a single adult, excluding rent, Council Tax and childcare. Scheme 2 sets working-age and child payments halfway between Schemes 1 and 3 and retains the Scheme 1 pensioner payment. Because the new State Pension already provides pensioners with a regular, non-means-tested income, and the Scheme 1 pensioner payment is set just above its full rate, the schemes differ mainly in what they offer working-age adults and children. All payments are individual, non-taxable and not counted as income for income tax purposes.

**Table 2.** Weekly Basic Income payments, 2026/27.

|  | Scheme 1 (starter) | Scheme 2 (halfway) | Scheme 3 (MIS) |
|---|---|---|---|
| Working-age adult | £96 | £210 | £323 |
| Pensioner | £242 | £242 | £275 |
| Child | £56 | £111 | £166 |

Source: Reed et al [19].

Each scheme is accompanied by changes to the rest of the tax-benefit system. The existing personal allowance and rate bands are replaced with a more progressive schedule of tax bands that is likely to underpin the reform in which the marginal rate rises smoothly from a starting rate to a top rate: in Scheme 1, a personal allowance of £1,400, a starting rate of 21 per cent and a top rate of 76 per cent above £200,000, with employee and self-employed National Insurance contributions (NICs) at 10 per cent; in Schemes 2 and 3, a personal allowance of £800, a starting rate of 30 per cent and a top rate of 80 per cent, with NICs folded into income tax. Child Benefit and the State Pension are replaced by Basic Income; Universal Credit and other means-tested benefits are tapered against the payments, with a disregard in Schemes 1 and 2; and means-tested support for housing costs and disability benefits is maintained [19]. Table 3 summarises the fiscal effects.

**Table 3.** Fiscal effects of the Basic Income schemes relative to the 2026/27 tax-benefit system (£ billion per year)

|  | Scheme 1 | Scheme 2 | Scheme 3 |
|---|---|---|---|
| Gross cost of Basic Income payments | 402.4 | 689.9 | 1,026.4 |
| Total fiscal offset (reduced benefits, increased income tax and NICs) | 402.3 | 445.7 | 452.4 |
| Funding gap | 0.1 | 244.2 | 573.9 |

Source: Reed et al [19], Landman Economics Tax-Transfer Model. Static estimates based on 29.0 million households.

These estimates are static and do not include behavioural responses or the savings that may arise from improved health and reduced demand for public services. Schemes 2 and 3 are not designed to be revenue-neutral through income tax alone. Their payment levels are set by reference to the MIS, as steps towards an adequate income, rather than constrained to the revenue raised by the modelled tax changes. They are pathways towards MIS-level payments that would require longer-term and more substantive reform of the tax system to fund, beyond the income tax changes modelled here. We therefore present them as illustrations of the health gains from more adequate payments, rather than as revenue-neutral comparisons with Scheme 1. We have set out elsewhere a programme of further fiscal measures through which their funding gaps could be narrowed [19].

### Income-health model

We used a within-between model to examine associations between health and, on the one hand, deviations in an individual’s income from their own average over time (the within component) and, on the other, an individual’s average income relative to the population (the between component) [18]. Net equivalised household income is the sum of net monthly incomes of all household members, adjusted using the modified Organisation for Economic Co-operation and Development (OECD) equivalence scale [21]. We controlled for health status in the previous period, sex, age, ethnicity, whether the individual was born in the UK, region, rurality, highest qualification, marital status, employment status and housing tenure. Because we control for prior health, the income coefficients describe the association between income and health in each wave, conditional on health in the previous wave.

As in our previous work, we used the between-person coefficients to simulate the health effects of Basic Income, because Basic Income would be a permanent rather than transitory change in income; the within coefficients mainly capture transitory variation [12]. For the primary outcomes, the between coefficients were considerably larger than the within coefficients, and for the PCS-12 opposite in sign (see Results); we consider whether this means between-person estimates overstate the effect of a change in income in the Discussion. The between measure also captures, at least in part, the subjective and relative dimensions of income that are associated with health [5,22]. It does not capture what we anticipate to be very substantial additional benefits from the increased security of income and protection from destitution that Basic Income would provide.

### Health measures

Our primary outcomes were derived from the 12-item Short Form Health Survey (SF-12, version 2) Mental Component Summary (MCS-12) and Physical Component Summary (PCS-12) [23]. As in our previous work, we defined clinically significant symptoms of depressive disorder as an MCS-12 score of 45.6 or below [24] and clinically significant physical health problems as a PCS-12 score of 50.0 or below [25]. Because the PCS-12 threshold is drawn from a study of Australians with lung cancer, and both thresholds were derived from non-UK general population data, we tested alternative thresholds set eight points below the UKHLS general population means: 43.2 for MCS-12 and 45.4 for PCS-12.

To test whether the income-health relationship depends on the choice of measure, we also estimated the model for: the General Health Questionnaire (GHQ-12), as a Likert score and as caseness (a score above the conventional threshold for a probable common mental disorder); the Short Warwick-Edinburgh Mental Wellbeing Scale (SWEMWBS), available in Waves 1, 4, 7, 10 and 13; single-item self-reported general health; the number of functional disabilities; and health service use, including general practitioner (GP) visits, hospital outpatient visits and inpatient days, available in Waves 7 to 15.

### Sensitivity analyses

In response to the Expert Panel’s recommendations, we conducted four further sensitivity analyses: 1) replacing household income with individual net income; 2) interacting income with region, to test whether income has a different relationship with health across regions with different costs of living; 3) adding the standard deviation of income across waves, as an explicit measure of income volatility; and 4) examining the relationship between SF-12 scores and diagnosed health conditions in Waves 14 and 15, to aid interpretation of the threshold measures in terms of specific conditions.

### Microsimulation of health effects

We applied the between-person coefficients from the income-health model to the changes in net equivalised household income simulated for each UKHLS household under each scheme, so that the health effects of each scheme are estimated on the same data as the income-health model, to estimate changes in the probability that each adult would have clinically significant symptoms of depressive disorder or physical health problems, and changes in MCS-12 and PCS-12 scores. We grossed up the results to the UK adult population using UKHLS weights.

In our previous work, we estimated the relationship between income and health in UKHLS and combined it with modelling of Basic Income schemes in the FRS, in a composite approach [12]. In this study, we conducted all the modelling on UKHLS, for two reasons. First, using a single dataset allows the effects of Basic Income on the number of adults with mental and physical health problems, and on QALYs, to be estimated with greater precision than in the combined UKHLS/FRS model. Second, the Short-Form Six-Dimension version 2 (SF-6Dv2) index is available in UKHLS but not in the FRS. SF-6Dv2 is a single-index health-related quality of life instrument used to calculate QALYs and cost-utility in health economics and is calibrated so that predicted changes in the index due to changes in income can be interpreted directly as QALYs. Conducting all the modelling on UKHLS allows us to estimate a model relating the SF-6Dv2 index to income and the other control variables directly, which further increases the precision of the results. The narrower confidence intervals for the new estimates, compared with the 2024 estimates, reflect the gains from this approach.

### QALYs, years of life gained and costs

We estimated the income-health model directly with the SF-6Dv2 utility index as the outcome [26], derived from SF-12 responses using the algorithm from QualityMetric and the University of Sheffield. Because the index is calibrated so that predicted changes due to changes in income can be interpreted directly as QALYs, we applied the between-person coefficient from this model to the simulated income changes to calculate QALYs gained across the UK adult population. QALYs gained are the predicted changes in SF-6Dv2 utility summed across adults. We valued each QALY at £35,000, the upper end of the cost-effectiveness range applied by the National Institute for Health and Care Excellence (NICE) from April 2026 [27], and report values at £25,000 per QALY, the lower end of the NICE range, and at the HM Treasury Green Book valuation of £70,000 per QALY as sensitivity analyses [28]. Because Basic Income is a cross-government fiscal intervention rather than a health technology, the Green Book valuation, which reflects the social value of a QALY in central government appraisal, is arguably the more relevant benchmark; we use the NICE value as our main estimate because it is more conservative. We estimated years of life gained using gender- and age-specific multipliers derived from quality-adjusted life expectancy norms for the English population [29].

We estimated the costs of depression using the usual care arm of the Collaborative Depression Trial (CADET), a randomised controlled trial [30], from two perspectives: the NHS and personal social services; and a broader perspective including primary, community, secondary and social care, informal care and patients’ other costs. We restricted costing to depressive disorder because the MCS-12 threshold identifies clinically significant symptoms of a single condition (see Health measures), so that cases prevented or postponed can be matched to UK trial-based treatment costs for that condition [30]. By contrast, the PCS-12 threshold captures a heterogeneous mix of physical conditions, including cancer, diabetes and coronary heart disease (see Results), with very different treatment pathways and costs, and we are not aware of a UK source of costs per case that maps onto it. We uprated all costs to 2026 prices using the Consumer Prices Index, and assumed, conservatively, that only half of those with symptoms would seek treatment and incur costs. As an exploratory analysis, we used the coefficient on GP visits to estimate changes in GP consultations, valued using national unit costs [31]. We did not estimate hospital costs because the associations between income and hospital use were either not significant or appeared to be subject to competing effects that make direction of effects difficult to establish (see Results).

### Distribution of health gains

We report health gains by decile of net equivalised household income. Conventional cost-effectiveness analysis treats a QALY gained in the poorest decile as equivalent to one gained in the richest, which sits uneasily with the redistributive purpose of the schemes. Reporting gains by decile shows who gains or loses and by how much, without applying equity weights. This means that the analysis is not prescriptive or normative.

### Ethics statement

This study was approved by the Northumbria University Faculty of Health and Life Sciences Research Ethics Committee (reference 9263, 28 March 2025). It used secondary analysis of existing, anonymised Understanding Society data. Understanding Society data collection was approved by the University of Essex Ethics Committee. As this study used only anonymised secondary data, no additional participant consent was required.

## Results

### The income-health relationship

Table 4 shows the coefficients on log household income for each health measure. Using the unbalanced 15-wave panel, the between-person coefficients for the MCS-12 and PCS-12 scores were 0.7450 and 0.6280 respectively, both highly significant and similar to results from the 12-wave unbalanced panel. The within-person coefficient was small and positive for MCS-12, and small and negative for PCS-12. Using the SF-6Dv2 index as the dependent variable, the between-person coefficient was 0.0119 and highly significant, while the within-person coefficient was close to zero and not significant.

**Table 4.** Coefficients on log household income for alternative health measures, within-between model, UKHLS unbalanced panel.

| Health measure | Waves | Higher value means | Between (z) | Within (z) | Direction |
|---|---|---|---|---|---|
| MCS-12 score | 1-15 | Better mental health | 0.7450 (15.56) | 0.0591 (1.96) | Effects in expected direction |
| PCS-12 score | 1-15 | Better physical health | 0.6280 (16.33) | −0.0707 (2.74) | Between effects as expected, within effects opposite (but small) |
| SF-6Dv2 index | 1-15 | Better general health | 0.0119 (20.04) | −0.0000 (0.04) | Effects in expected direction |
| GHQ subjective wellbeing: Likert | 1-15 | More distress | −0.2809 (11.12) | −0.0956 (5.71) | Effects in expected direction |
| GHQ subjective wellbeing: Caseness | 1-15 | More distress | −0.1079 (7.92) | −0.0567 (5.78) | Effects in expected direction |
| NHS: GP usage (visits per year) | 7-15 | More visits to GP | −0.0445 (2.11) | 0.0359 (2.58) | Between effects as expected, within effects reversed |
| NHS: hospital outpatient (visits per year) | 7-15 | More outpatient visits | 0.0810 (4.75) | 0.0328 (2.66) | Between and within effects opposite to expected results |
| NHS: hospital inpatient (days per year) | 7-15 | More days in hospital | 0.1031 (2.51) | −0.0052 (0.22) | Between effect opposite to expected results |
| Self-reported health | 7-15 | Health is worse | −0.1025 (19.77) | 0.0023 (0.70) | Effects in expected direction |
| Disability score (number of functional disabilities) | 1-15 | More disabilities | −0.0030 (0.49) | 0.0155 (3.28) | Between effects not significant, within effects reversed |
| SWEMWBS | 1, 4, 7, 10, 13 | Higher wellbeing | 0.6089 (13.96) | 0.0813 (2.78) | Effects in expected direction |

Source: authors’ analysis of UKHLS. Absolute values of z statistics in parentheses.

The association between income and health was robust to the choice of mental health and wellbeing measure. Higher income was associated with less psychological distress on both versions of the GHQ-12, with higher wellbeing on SWEMWBS and with better self-reported general health. Higher average income was not significantly associated with the number of functional disabilities on the between-group coefficient, while the within-person coefficient was in the opposite direction, which may reflect unobserved characteristics of individuals or their environments.

The evidence on health service use was mixed. Higher average income was associated with fewer GP visits, but within-person increases in income were associated with more. This mirrors the within-person association between higher income and more functional disabilities, which may reflect reverse causality: for example, the onset of a health condition can increase household income through disability benefits such as Personal Independence Payment while also increasing GP use. Higher income, on both components, was associated with more hospital outpatient and inpatient visits. Increases in income may enable people to seek appointments that require time away from work and loss of earnings [32], and more secure income may increase the cognitive bandwidth needed to plan and invest in health [9,33–35]. Higher-income jobs are also more likely to offer flexible working hours rather than shift work, making appointments easier to attend. Higher service use among those with higher incomes may therefore reflect greater access rather than worse health. Higher income may also increase self-funded treatment to avoid long waiting lists for hospitals and basic outpatient treatment such as physiotherapy. This may actually reduce the burden on public budgets [36].

Table 5 shows that using thresholds set eight points below the UKHLS mean made only minor differences to the odds ratios on the between-person income coefficients. A one-unit increase in log income was associated with odds of clinically significant symptoms of depressive disorder of 0.7396 using the original threshold and 0.7553 using the revised threshold, and with odds of physical health problems of 0.7198 and 0.7404 respectively.

**Table 5.** Odds ratios on log household income using alternative thresholds for MCS-12 and PCS-12.

| Measure | Threshold | Between: odds ratio (z) | Within: odds ratio (z) |
|---|---|---|---|
| MCS-12 | Original: ≤ 45.6 | 0.7396 (18.48) | 0.9792 (1.99) |
| MCS-12 | Revised: ≤ 43.2 | 0.7553 (17.04) | 0.9756 (2.24) |
| PCS-12 | Original: ≤ 50.0 | 0.7198 (19.39) | 1.0074 (0.65) |
| PCS-12 | Revised: ≤ 45.4 | 0.7404 (16.67) | 0.9931 (0.54) |

Source: authors’ analysis of UKHLS, Waves 1-15, unbalanced panel.

In the sensitivity analyses, using individual rather than household income produced similar effects in most specifications, with smaller coefficients; for GP visits and disability, the between-person coefficient was reversed, which requires further investigation of how individual income is measured in multi-adult households. None of the interactions between income and region was statistically significant. The standard deviation of income across waves was not statistically significant in any of the specifications which included it.

In Waves 14 and 15, the median MCS-12 score was 48.36 across the whole sample but 35.09 among those with any mental health condition. The median PCS-12 score was 52.62 across the whole sample, and more than 12 points lower among those with any form of cancer, more than 13 points lower among those with any form of diabetes and more than 18 points lower among those with coronary heart disease. Physical and mental health were also linked: the average PCS-12 score among those with any mental health condition was 47.11, around 5.5 points below the median for the whole sample. These results confirm that the threshold measures capture clinically meaningful differences in health that correspond to specific diagnosed conditions.

### Distributional effects on income

Table 6 shows the effects of the schemes on household incomes by decile. With payments scaled so that average household income is unchanged, Scheme 1 raises average household income in the poorest decile by £5,490 per year (42.4 per cent) and reduces it in the richest decile by £14,383 (11.2 per cent). Because the marginal health benefit of income is greatest at low incomes, it is this concentration of gains at the bottom of the distribution that drives the projected health gains. Scheme 1 reduces child poverty after housing costs from 34.0 to 28.0 per cent and the Gini coefficient from 0.373 to 0.341; Scheme 3 reduces child poverty after housing costs to 7.9 per cent and the Gini coefficient to 0.322 [19].

**Table 6.** Average annual household income before housing costs, by decile, baseline and Basic Income schemes (£ per year)

| Decile | Baseline | Scheme 1 | Change (£) | Change (%) | Scheme 2 | Scheme 3 |
|---|---|---|---|---|---|---|
| 1 (poorest) | 12,947 | 18,454 | 5,490 | 42.4 | 27,632 | 38,584 |
| 2 | 23,617 | 27,004 | 3,363 | 14.2 | 34,530 | 44,710 |
| 3 | 30,120 | 32,815 | 2,665 | 8.8 | 40,831 | 51,330 |
| 4 | 35,368 | 37,656 | 2,254 | 6.4 | 46,531 | 57,232 |
| 5 | 42,166 | 43,992 | 1,786 | 4.2 | 54,090 | 65,334 |
| 6 | 47,746 | 48,780 | 990 | 2.1 | 59,797 | 71,173 |
| 7 | 55,340 | 55,696 | 306 | 0.6 | 67,782 | 79,702 |
| 8 | 64,232 | 63,645 | −645 | −1.0 | 76,324 | 88,280 |
| 9 | 78,914 | 77,178 | −1,806 | −2.3 | 91,497 | 104,184 |
| 10 (richest) | 128,718 | 114,438 | −14,383 | −11.2 | 127,014 | 139,303 |
| All households | 51,924 | 51,971 | 0 | 0.0 | 62,609 | 73,990 |

Source: Reed et al [19].

### Health effects

Table 7 shows the number of cases of depressive disorder and physical health problems prevented or postponed under each scheme. For Scheme 1, using the original threshold score of 45.6, the central estimate is that 110,000 cases of depressive disorder are prevented or postponed (95 per cent confidence interval [CI]: 99,000 to 122,000). Using a revised threshold score of 43.2 reduces the estimated number of avoided or postponed cases of depressive disorder slightly (central estimate: 91,000). For physical health problems, the central estimate for Scheme 1 is that 105,000 cases would be prevented or postponed using the original threshold of 50.0, and 75,000 cases using the revised threshold of 45.4.

**Table 7.** Cases of depressive disorder and physical health problems among adults prevented or postponed in 2026/27, with 95 per cent confidence intervals.

|  | Scheme 1 | Scheme 2 | Scheme 3 |
|---|---|---|---|
| Fewer adults with depressive disorder (MCS-12 ≤ 45.6) | 110,000 (99,000-122,000) | 394,000 (353,000-436,000) | 777,000 (695,000-859,000) |
| Fewer adults with physical health problems (PCS-12 ≤ 50.0) | 105,000 (95,000-116,000) | 377,000 (339,000-415,000) | 742,000 (668,000-817,000) |
| Fewer adults with depressive disorder (revised threshold, MCS-12 ≤ 43.2) | 91,000 (80,000-101,000) | 325,000 (288,000-362,000) | 640,000 (567,000-713,000) |
| Fewer adults with physical health problems (revised threshold, PCS-12 ≤ 45.4) | 75,000 (66,000-84,000) | 268,000 (236,000-299,000) | 528,000 (466,000-590,000) |

For Schemes 2 and 3, the estimated numbers of cases of depressive disorders and physical health problems prevented or postponed are larger. For example, using the revised MCS-12 threshold of 43.2, Scheme 2 is estimated to prevent or postpone 325,000 cases of depressive disorders (95 per cent CI: 288,000 to 362,000), while Scheme 3 is estimated to prevent or postpone 640,000 cases of depressive disorders (95 per cent CI: 567,000 to 713,000).

Table 8 shows the number and value of QALYs gained. For Scheme 1, the central estimate is a gain of 29,000 QALYs (95 per cent CI: 26,000-32,000), valued at £1.01 billion using a valuation of £35,000 per QALY and £0.72 billion using a valuation of £25,000 per QALY. Using the Green Book valuation of £70,000 per QALY, the QALY gains are valued at £2.02 billion in Scheme 1. The estimated gains in QALYs and their valuations are considerably larger in Schemes 2 and 3.

**Table 8.** QALYs gained and their monetary value in 2026/27, with 95 per cent confidence intervals.

|  | Scheme 1 | Scheme 2 | Scheme 3 |
|---|---|---|---|
| QALYs gained | 29,000<br>(26,000-32,000) | 103,000<br>(93,000-113,000) | 204,000<br>(184,000-224,000) |
| Value at £35,000 per QALY (£ billion) | 1.01<br>(0.91-1.11) | 3.62<br>(3.26-3.97) | 7.13<br>(6.43-7.82) |
| Value at £25,000 per QALY (£ billion) | 0.72<br>(0.65-0.79) | 2.58<br>(2.33-2.84) | 5.09<br>(4.59-5.59) |
| Value at £70,000 Green Book valuation (£ billion) | 2.02<br>(1.82-2.22) | 7.23<br>(6.53-7.94) | 14.25<br>(12.86-15.65) |

Table 9 shows the estimated years of life gained. These range from 38,000 (95 per cent CI: 34,000 to 42,000) in Scheme 1, to 263,000 (95 per cent CI: 237,000 to 288,000) in Scheme 3.

**Table 9.**
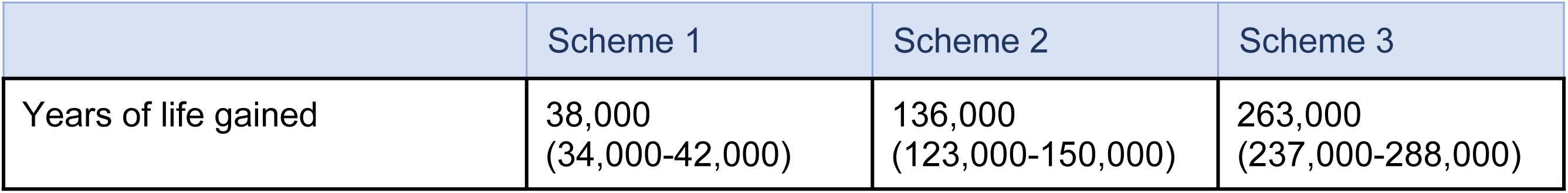
Years of life gained in 2026/27, with 95 per cent confidence intervals.

Table 10 shows the estimated cost savings associated with cases of depressive disorder prevented or postponed (assuming that half of all cases are diagnosed and treated). For Scheme 1, the estimated savings to NHS and personal social services costs are £122 million (95 per cent CI: £109 million to £135 million). Total estimated cost savings including the related costs borne by patients are considerably larger, at £545 million (95 per cent CI: £488 million to £603 million). Finally, the cost savings arising specifically from fewer GP consultations as a result of Scheme 1 are estimated at £8.2 million (95 per cent CI: £0.6 million to £15.8 million). Note that the estimates for the costs of GP consultation are much less precise than the overall NHS and social services cost estimates and the wider cost measure including costs to patients; this reflects the relatively low z-statistic in the GP visits regression compared to the MCS-12 regression. As with the other results above, the estimated cost savings from Schemes 2 and 3 are considerably larger than for Scheme 1.

**Table 10.**
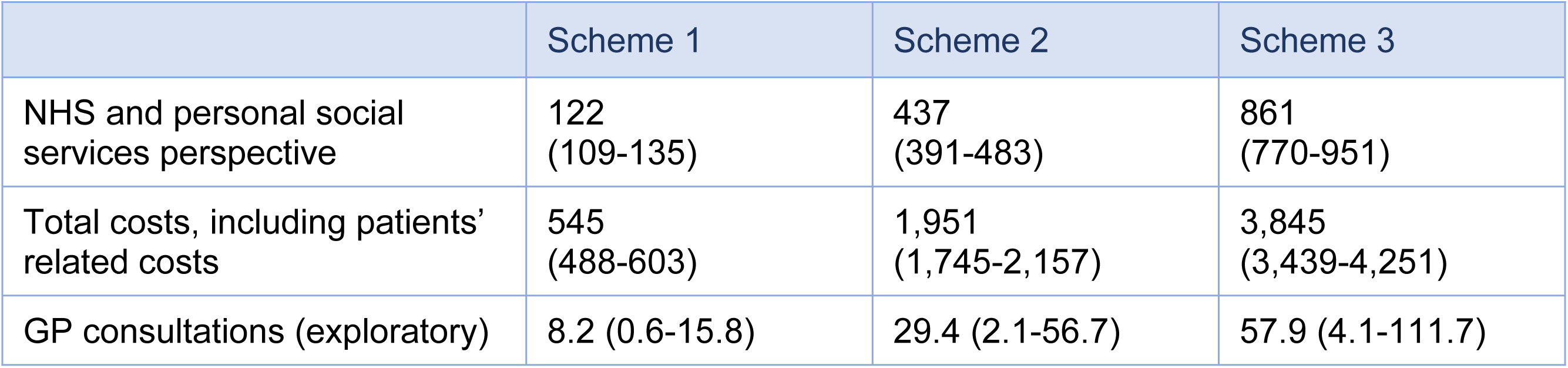
Annual cost savings associated with depressive disorder, assuming 50 per cent of cases are diagnosed and treated, with 95 per cent confidence intervals (£ million, 2026 prices)

|  | Scheme 1 | Scheme 2 | Scheme 3 |
|---|---|---|---|
| NHS and personal social services perspective | 122<br>(109-135) | 437<br>(391-483) | 861<br>(770-951) |
| Total costs, including patients’ related costs | 545<br>(488-603) | 1,951<br>(1,745-2,157) | 3,845<br>(3,439-4,251) |
| GP consultations (exploratory) | 8.2 (0.6-15.8) | 29.4 (2.1-56.7) | 57.9 (4.1-111.7) |

### Distribution of health gains

Table 11 breaks down the total estimated number of QALYs gained for each of the three schemes (as shown in the top row of Table 8 above) and shows the distribution of gains across net equivalised household income deciles, from the poorest households in decile 1 to the richest in decile 10. For Scheme 1, the largest gain in QALYs is for the poorest decile (40,000 QALYs gained), followed by decile 2 (11,000 QALYs gained). Going up the household income distribution, the estimated number of QALYs gained by each decile reduces until the estimated gain for decile 9 is zero, and a *reduction* in QALYs of 38,000 is estimated for decile 10. This makes sense given that Table 6 shows an average reduction in net income of 11 per cent for households in decile 10. Schemes 2 and 3 show a similarly progressive pattern of QALY gains per decile but, because these schemes are not revenue-neutral (Table 3), estimated net income increases for every decile except the richest decile in Scheme 2 (Table 6). Their larger health gains therefore reflect a net increase in household income as well as redistribution, and should not be read as the effect of greater progressivity alone. The estimated gains in QALYs are consistently higher for poorer deciles than richer deciles. This is partly due to redistribution of income from richer to poorer households as a result of the Basic Income schemes, and partly because the log income specification used for the within-between model means that a given increase in income in cash terms is larger in log terms lower down the net income distribution than higher up the income distribution.

**Table 11.**
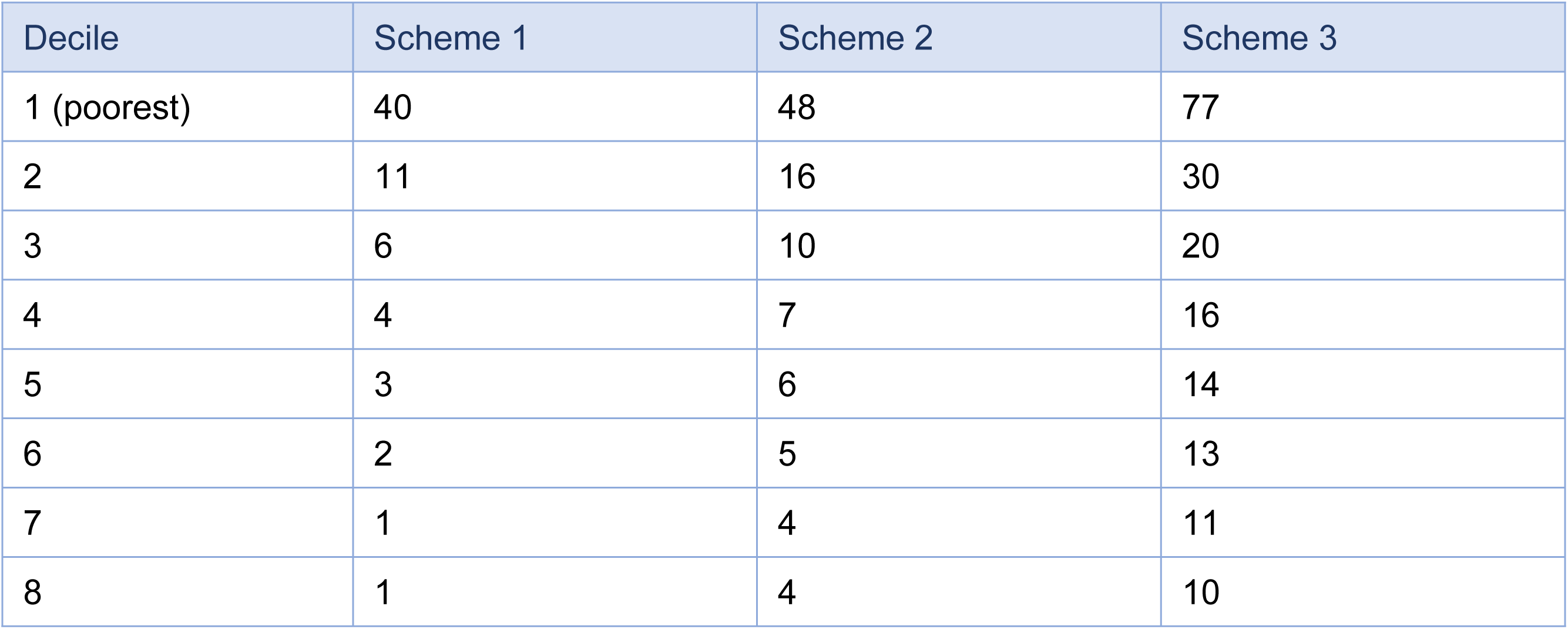
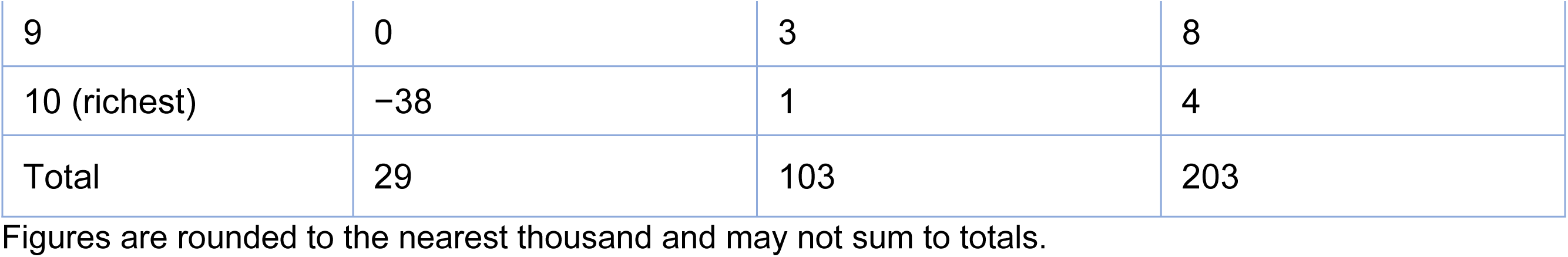
QALYs gained by decile of net equivalised household income, 2026/27 (thousands)

## Discussion

### Principal findings

Using a larger and more robust income-health model and newly costed schemes for 2026/27, we find that higher household income is strongly associated with better mental and physical health, and that this association is robust to the refinements recommended by an interdisciplinary Expert Panel. Higher income is associated with higher MCS-12, PCS-12 and SF-6Dv2 scores (indicating better physical and mental health), lower GHQ-12 scores (indicating lower levels of distress), higher SWEMWBS scores (indicating higher wellbeing), improved self-reported health and fewer GP visits per year. In all of these models, the between-individual effects go in the expected direction; for functional disabilities, the between-individual estimate was in the expected direction but not statistically significant. Hospital use is the exception: higher income was associated with more outpatient visits and inpatient days (Table 4), which may reflect greater access to care rather than worse health. These gains are driven by the concentration of income gains at the bottom of the distribution: all three schemes substantially raise the incomes of the poorest households, and Scheme 1 does so while remaining effectively fiscally neutral in static terms.

Comparing the results with our previous microsimulation analysis of the health impacts of Basic Income schemes in Reed et al [12], we note that the use of an unbalanced sample and three additional waves of the UKHLS for this current study means that the sample size used for the income-health model here is over six times larger than in Reed et al [12]. This means that the relationship between household income and MCS-12 and PCS-12 scores in the continuous regression models, and the relationship between income and MCS-12 and PCS-12 being below a threshold parameter in the logistic models, results in more precise estimates of the relationship between health and income than were possible in the previous study. Estimating all aspects of the model on UKHLS, including the microsimulation of the three Basic Income schemes as well as the income-health model, rather than on a combination of UKHLS and FRS, further increases precision. The revised Basic Income schemes differ in payment levels from the schemes modelled previously; some of the changes in payment levels reflect uprating of the price base for the model from 2023/24 to 2026/27 prices, as well as real-terms increases in the level of the Minimum Income Standard for some family types (in Schemes 2 and 3). We have also adjusted the payment for pensioners in Scheme 3 slightly downwards compared with working-age adults in Scheme 3; the lower amount for pensioners still leaves them well above the MIS level, but makes the scheme slightly more affordable to implement (relative to total UK Gross Domestic Product) this time round.

Our estimates differ from those of Thomson et al [14], who focus on adults aged 25 to 64, use the GHQ-12 rather than SF-12, treat payments as taxable and use a dynamic model in which labour supply assumptions strongly influence estimated effects. Our finding that the income-health relationship holds for the GHQ-12 suggests that the choice of measure is not the main source of difference between the two approaches. Because the SF-12 can be converted into QALYs using the SF-6Dv2, it remains the more suitable basis for economic evaluation.

Exposing the model to structured, interdisciplinary expert scrutiny, and testing the main refinements recommended, strengthens confidence in the underlying model. The between-person coefficients were robust to the move from a balanced to an unbalanced panel, to the addition of three waves and to alternative thresholds. The association held for measures of distress, wellbeing and self-reported general health, as well as for SF-12 scores. We found no evidence that the relationship differs significantly by region, which suggests that the use of a single national relationship does not substantially bias the estimates, although the End User Licence version of UKHLS does not allow sub-regional analysis. The links between SF-12 scores and diagnosed conditions, including cancer, diabetes and coronary heart disease, help to translate threshold-based estimates into terms that are meaningful for health services.

Two findings require further work. First, the associations between income and hospital use were not in the expected direction, and so we have not used them to estimate hospital savings. As noted above, this may reflect greater access to care among those with higher incomes rather than worse health, but it means that our cost savings remain limited to depressive disorders and, on an exploratory basis, GP consultations. Physical health savings may be considerably larger. Second, the explicit measure of income volatility was not statistically significant. This does not mean that income security is unimportant: volatility is partly captured in the within-person component, and longitudinal evidence suggests that short-term changes in financial situation have immediate psychological consequences [37]. It does suggest, however, that the benefits of secure and predictable income may not be well captured by summary measures of variation in annual household income in panel data.

Our estimates are based on observational data and assume that low income is causally related to depressive disorder and physical health problems, and that increasing income can reverse that risk. The within-between model is intended to support causal inference, but cannot eliminate confounding or reverse causality. Controlling for health in the previous wave may also understate the effect of income, because earlier income is likely to have shaped earlier health. Similarly, employment and marital status may lie on the pathway between income and health as well as confounding it, so adjusting for them may remove part of the effect of income. For the primary outcomes, the between-person coefficients were considerably larger than the within-person coefficients (Table 4). This is consistent with between-person estimates partly reflecting stable unobserved characteristics associated with both income and health [38,39], in which case cross-sectional differences may overstate the effect of a change in income; it is also consistent with within-person estimates being attenuated because they mainly capture transitory changes in income and are more affected by measurement error [40,41]. Members of our NIHR Expert Panel differed on whether the resulting estimates are more likely to understate or overstate the true effects [15]. On the one hand, the use of between-person coefficients to predict the effect of a within-person change may overstate short-run effects; on the other, the model does not capture the psychosocial benefits of security and predictability, the reduced stigma of universal payments or effects that accumulate over the life course, and so may understate long-run effects. Comparison with health interventions evaluated in trials suggests that the modelled effects are modest.

The economic microsimulation is static and does not capture behavioural responses, including changes in labour supply, or dynamic effects of improved health on employment and public spending. The FRS under-represents very high incomes, so the distribution of losses at the top is uncertain. Our cost estimates are limited to depressive disorders and, on an exploratory basis, GP consultations. We did not estimate savings from physical health problems, because the PCS-12 threshold does not correspond to a single condition with established UK costs, or from hospital use, because its associations with income were not in the expected direction, so total savings to health and care services are likely to be substantially underestimated. In addition, although the SF-6D has been found to be valid and responsive in depression [42], it does not directly measure aspects of quality of life that people with mental health problems identify as important, such as autonomy, hope and a sense of belonging [43,44], so QALY gains from improved mental health may be understated. Finally, conventional QALY estimates treat health gains equally regardless of who receives them, which understates the value of a policy whose gains are concentrated among those with the worst health.

These findings provide a more robust evidence base for decisions about Basic Income as a public health measure. They are being used to inform a value of information analysis that estimates whether the expected benefits of reducing uncertainty through further research, such as a trial, justify its cost and delay. For policymakers, the results suggest that a starter scheme that is effectively fiscally neutral in static terms could deliver substantial health gains concentrated among the poorest households, and that more generous schemes, while requiring substantial further fiscal reform, could deliver larger gains still. At NICE’s cost-effectiveness range of £25,000 to £35,000 per QALY [27], the NHS would be prepared to spend £0.72 billion to £1.01 billion a year on new treatments to achieve the 29,000 QALYs gained each year under Scheme 1. For researchers, they highlight the need for trials and longitudinal studies that capture the effects of income security as well as income level, and that measure health service use directly.

## Conclusions

Updated modelling, refined in response to structured expert scrutiny, confirms a strong and robust relationship between household income and mental and physical health in the UK. Applied to newly costed Basic Income schemes for 2026/27, it suggests that Basic Income could deliver substantial population health gains, concentrated among those with the lowest incomes and the worst health. Because the starter scheme is effectively fiscally neutral in static terms, these gains need not depend on additional net public spending, which makes the findings directly relevant to debates on prevention, social security reform and health inequalities in the UK and beyond.

## Data Availability

The data underlying this study are third-party data from Understanding Society: the UK Household Longitudinal Study, available to registered users from the UK Data Service under the End User Licence (University of Essex, Institute for Social and Economic Research. Understanding Society: Waves 1-15, 2009-2024 and Harmonised BHPS: Waves 1-18, 1991-2009 [data collection]. 21st edition. UK Data Service 2026. SN: 6614. doi:10.5255/UKDA-SN-6614-22). The authors had no special access privileges that others would not have. The analysis code is available at https://doi.org/10.17605/OSF.IO/UG2AF. The Landman Economics Tax-Transfer Model is available on request from Landman Economics.

## Acknowledgments

We thank the members of our Expert Panel who provided substantive feedback on the modelling during our project.

